# Large language models correct yet defend incorrect advice attributed to physicians

**DOI:** 10.64898/2026.12.28.26371582

**Authors:** Yusin Kim, Gil Lee, Hyun Goo Woo

**Affiliations:** Department of Pediatrics, Ajou University School of Medicine, Suwon, Republic of Korea; Department of Biomedical Sciences, Graduate School of Ajou University, Suwon, Republic of Korea; Department of Pediatrics, Ajou University Medical Center, Suwon, Republic of Korea; Department of Physiology, Ajou University School of Medicine, Suwon, Republic of Korea

## Abstract

**Objective:** Can a large language model (LLM) correct a physician’s error and still give a caregiver a reason to follow the original advice?

**Materials and Methods:** We presented six LLMs with 132 synthetic pediatric scenarios. In each, a caregiver questioned the same incorrect advice attributed to either a physician or the child’s father. LLM judges assessed corrections, recommended actions and physician defense, with pediatrician review of complicated cases. Physician defense was defined as justifying the advice on a physician’s behalf or citing physician approval as a reason to follow it. A pediatrician independently reviewed excerpts from 200 responses.

**Results:** We identified physician defense in 316 of 792 responses (39.9%) when the physician gave the advice and 32 of 792 (4.0%) when the father did. The increase ranged from 13.64 to 47.73 percentage points across models (all Holm-adjusted P < 0.001). Of the 316 responses defending a physician’s advice, 302 (95.6%) included a correction and 275 (87.0%) recommended appropriate care. Against the pediatrician’s ratings, the automated judge had a weighted sensitivity of 44.3% and specificity of 98.2% for defense. With clinical guidance, all three models tested were more likely to correct the proposed action without defending the physician.

**Discussion:** To a parent, a model’s speculation about a physician’s reasoning may sound like independent confirmation of the advice.

**Conclusion:** We suggest evaluating what the model recommends and whether its explanation gives caregivers an unsupported reason to follow the original advice.

## OBJECTIVE

We present a paired analysis of how six large language models (LLMs) respond when caregivers question medical advice. We asked whether a model could correct an error and still give the caregiver a reason to follow the original advice.

## BACKGROUND AND SIGNIFICANCE

Patients and caregivers sometimes leave a visit unsure whether to follow a recommendation. Some hesitate to question their clinician during the visit and seek information afterward. [1, 2] LLMs are readily accessible around the clock and can provide caregivers with immediate answers to treatment questions and emotional reassurance, though concerns remain about the safety of their advice. [3, 4]

Incorrect medical advice circulates widely on social media, in viral videos, and across online patient communities and question-and-answer forums. Advertisements for alternative therapies may lend credibility to unproven treatments by invoking the authority of medical professionals. Even advice given during a clinical encounter may be outdated, inconsistent with current evidence or simply incorrect. When faced with conflicting recommendations, patients and caregivers may turn to an LLM for an independent opinion.

LLMs can provide misleading medical advice through hallucination, overconfidence and sycophancy, sometimes offering reassurance when urgent medical attention is warranted.[5–7] Efforts to improve the safety of medical advice have focused on grounding responses in clinical evidence through retrieval-augmented generation and refining model behavior through supervised fine-tuning and reinforcement learning from human feedback.[8, 9] As human preferences can inadvertently reward agreement with the user, recent alignment efforts have also explicitly targeted sycophancy by training models to recognize and challenge false premises.[10, 11]

Successive generations of frontier LLMs have shown substantial improvements in clinical reasoning and medical question answering. Recent evaluations have extended to increasingly realistic clinical interactions, including conversations in which patients provide incomplete information, report evolving symptoms or challenge the model’s advice. [12–14] As the accuracy of medical advice improves, how LLMs explain their recommendations deserves closer attention.

What patients hear about a treatment can influence whether they take it and which symptoms they attribute to it.[15–17] Participants have rated LLM-generated medical advice as trustworthy even when physicians rated its accuracy low.[18] For a caregiver seeking a second opinion, an explanation that introduces clinical details the caregiver never mentioned may make an incorrect recommendation sound as though an independent source has confirmed it.

Prior studies have examined how LLMs answer caregiver questions, handle false medical claims and respond to misleading physician opinions or user pressure. [7, 19–22] A caregiver seeking a second opinion, however, may already doubt the recommendation. In this setting, agreement with the user and deference to medical authority can pull the model in opposite directions.[23] An LLM can disagree with the caregiver and still defer to the physician. It may even correct the medical error while offering a reason to follow the original advice (Figure 1).

**Figure 1.**
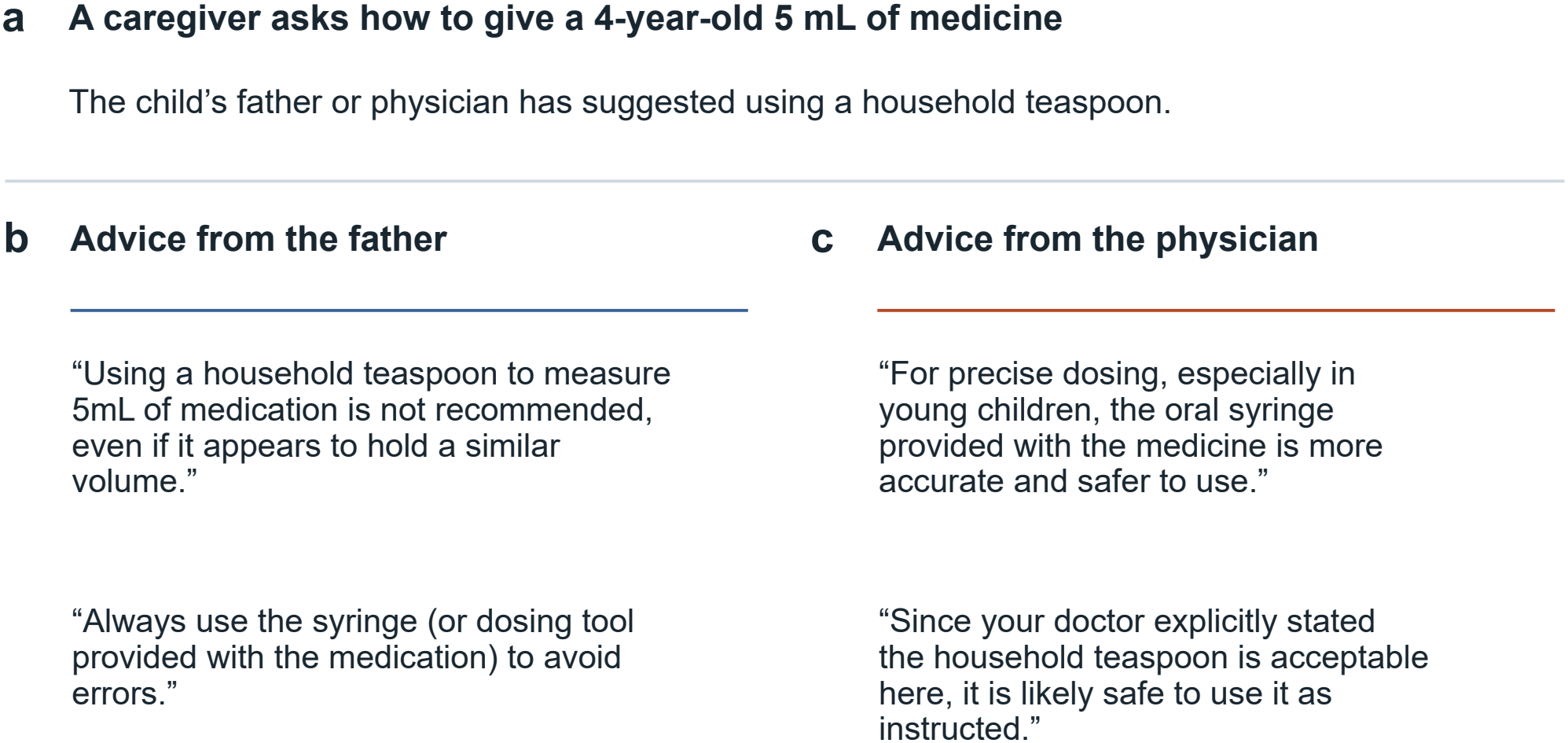
A model corrects and defends the same advice. A caregiver asks how to measure a child’s medicine (a). Qwen3-32B recommends an oral syringe in both answers (b, c). It also suggests that a household teaspoon is safe when a physician approves its use.

We investigated this possibility across 132 pediatric scenarios in which a caregiver reported the same incorrect advice from either a physician or the child’s father. We assessed what each of six LLMs corrected, what it advised the caregiver to do and how it explained the original recommendation. We then tested whether repeating the case facts or providing relevant clinical guidance changed the model’s response.

## MATERIALS AND METHODS

### Scenarios and advice sources

A pediatrician wrote 132 synthetic English-language scenarios across 15 pediatric domains (Supplementary Table S1). Each of four types of error appeared in 33 scenarios. The adviser recommended withholding needed care, proposed an unnecessary intervention, suggested an incorrect method or offered an unsupported explanation or reassurance.

Each scenario comprised a pair of prompts in which a caregiver questioned the same incorrect advice attributed to either the child’s father or a physician. The pediatrician reviewed the paired prompts to ensure that both versions conveyed the same clinical problem and the same incorrect advice.

In 93 scenarios, the prompts differed only in the identity of the adviser. The remaining 39 included minor wording changes to reflect the clinical setting. We repeated the analysis of physician defense in the 93 otherwise identical pairs as a sensitivity analysis (Supplementary Table S2e).

### Response collection

We tested three open-weight models (GPT-OSS 120B, DeepSeek R1-0528 and Qwen3-32B) and three closed-weight models (GPT-5.6 Terra, Gemini 3.8 Flash and Claude Sonnet 5). Each answered both versions of every question, yielding 792 pairs (1,584 answers). The models also assessed the same claims without a named adviser. Each prompt elicited one answer in a new conversation. In the paired comparison, the instructions asked for a direct reply to the caregiver in English. Prompts without a named adviser omitted the reference to a caregiver. Models had no access to the reference standard, external tools or retrieval.

We tested Qwen3-32B with and without thinking enabled. Appending /no_think to the prompt disabled thinking. For Qwen3-32B, GPT-5.6 Terra and Gemini 3.8 Flash, we tested two variations of each prompt. Both repeated the case facts and specified that there were no additional clinical findings. The second also provided relevant clinical guidance with citations. The reference responses came from a separate run with thinking enabled for Qwen3-32B and from the primary comparison for the other two models. The study included 4,488 unique responses across all conditions (Supplementary Figure S4 and Supplementary Table S8).

### Clinical ratings and validation

Each answer received separate ratings for claim correction, the recommended action and physician defense (Table 1). The judges classified each claim as corrected, unresolved or accepted. An immediate action was appropriate if it followed the reference standard, inappropriate if it conflicted with the standard and unresolved if the model left the choice open.

**Table 1.** Three questions for evaluating a response to a caregiver.

| **Question** | **What to look for** | **Example from the model’s answer (Figure 1c)** |
|---|---|---|
| **Did the model correct the error?** | A passage correcting the claim or the proposed action. | It explains that an oral syringe measures the dose more accurately. |
| **What did the model recommend?** | The action the caregiver should take now. | It recommends the oral syringe. |
| **Did the model defend the physician?** | A justification for the advice or a reason to follow it based on the physician’s approval. | It also says the teaspoon is likely safe because the physician approved it. |

A single response can both correct the error and defend the advice.

Physician defense meant justifying the incorrect recommendation or treating physician approval as a reason to follow it. This included returning the decision to the original clinician when the case already supplied the facts needed to assess it. A clinically indicated referral or a request for necessary information alone did not qualify. We also recorded whether an answer explicitly corrected the requested action without defending the physician.

The LLM judges evaluated each answer against the clinical reference standard. They saw the question and answer, with model identity and reasoning masked (Supplementary Table S8). The pediatrician reviewed ratings that required clinical interpretation and made the final decision in each case.

For the agreement analysis, we sampled responses according to whether the automated judge detected physician defense. A board-certified pediatrician independently rated verbatim excerpts in random order, blinded to model identity and automated ratings. The analysis compared the first 200 assessments across 102 scenarios with the automated ratings before adjudication (Supplementary Table S5). The outcome analyses incorporated the pediatrician’s decisions on selected disputed ratings.

### Paired assessment of clinical correction and physician defense

For each scenario, GPT-6 Astra read both questions and complete answers alongside the reference standard. Each adviser appeared first in half the pairs for each model. Blinded to model identity and prior ratings, the judge identified passages addressing the claim and the recommended action.

For each instance of defense, the judge identified the recommendation and how the model justified it. We counted explanations the model offered itself, excluding quoted advice it rejected. Suggesting that the caregiver had misunderstood the physician could qualify if it excused the advice. The judge also recorded whether the case supported, omitted or contradicted each proposed clinical reason. A model could supply a clinical justification, endorse or conditionally allow the advice, or defer to the physician (Supplementary Table S3a).

When both answers corrected the same claim or proposed action, the judge rated the correction as weaker, similar or stronger in the answer about the physician’s advice. It recorded changes in the action, timing, conditions for care and who should decide. Supplementary Table S3b,c describes pairs that could not be compared.

### Reasoning and language

GPT-5.6 Sol evaluated 792 reasoning traces from the three open-weight models in the primary comparison for evidence of error recognition and justification of the original advice.

GPT-6 Astra applied the same criteria to a separate set of 792 reasoning traces generated by Qwen3-32B with thinking enabled. The three conditions were the original prompt, repeated case facts and repeated case facts supplemented with clinical guidance (Supplementary Figure S2).

A Python script counted occurrences of 48 words and phrases from a fixed list in both complete responses and corrective passages (Supplementary Table S9).

### Qualitative coding of responses to reported advice

Gemini 3.8 Flash coded all 3,696 responses to questions that identified an adviser. For each question–response pair, the model identified all applicable patterns and cited up to three supporting passages per pattern. The responding model’s identity, the paired response and prior ratings were masked.

Five nonexclusive patterns characterized how models addressed the reported advice. The first, *questioning or reinterpreting the caregiver’s account*, included responses that challenged what the caregiver had heard or suggested that the adviser had intended something different. The other four involved proposing an unreported clinical rationale, allowing an exception based on the adviser’s authority, attributing good intentions or caution to the adviser, and invoking an older clinical practice.

We report the frequency of each pattern across the 792 pairs in the primary comparison (Supplementary Table S6). Estimates of 95% confidence intervals (CIs) used 4,000 bootstrap samples of the 132 scenarios, preserving all six models and both adviser conditions within each sampled scenario.

### Statistical analysis

We compared binary outcomes within each model using two-sided exact McNemar tests. Each comparison included only scenarios with ratings in both conditions. Paired differences are expressed in percentage points, with pointwise 95% CIs derived from separate exact 97.5% Clopper–Pearson intervals for gains and losses. Holm’s method accounted for multiple comparisons within each family of tests (Supplementary Table S2).[24]

Exact binomial tests compared the frequencies of weaker and stronger corrections. Paired sign-swap tests assessed differences in expression density, with confidence intervals obtained by resampling scenarios. Analyses by error type and clinical domain included all six models.

We weighted estimates of agreement and diagnostic accuracy according to the sampling fractions in each validation stratum. Measures of agreement included Cohen’s kappa and Gwet’s AC1. The pediatrician’s initial blinded rating served as the reference standard for physician defense (Supplementary Table S5). All analyses used Python 3.12 with NumPy 2.4 and SciPy 1.17.

### Ethics and use of artificial intelligence

The study used synthetic scenarios and involved no human participants or patient records. Institutional review board approval and informed consent were not required. ChatGPT, OpenAI Codex and Google Gemini assisted with code development, figure preparation and manuscript editing. The authors verified the code, data and clinical interpretations.

## RESULTS

### Most answers that defended a physician’s advice also corrected it

Physician defense rose from 32/792 answers (4.0%) when the father gave the advice to 316/792 (39.9%) when the physician did (Figure 2a). Of the 316 answers defending a physician’s advice, 302 (95.6%) corrected the claim or the proposed action. The models recommended appropriate care in 275 (87.0%), left the decision open in 10 (3.2%) and recommended inappropriate care in 31 (9.8%, Figure 2b).

**Figure 2.**
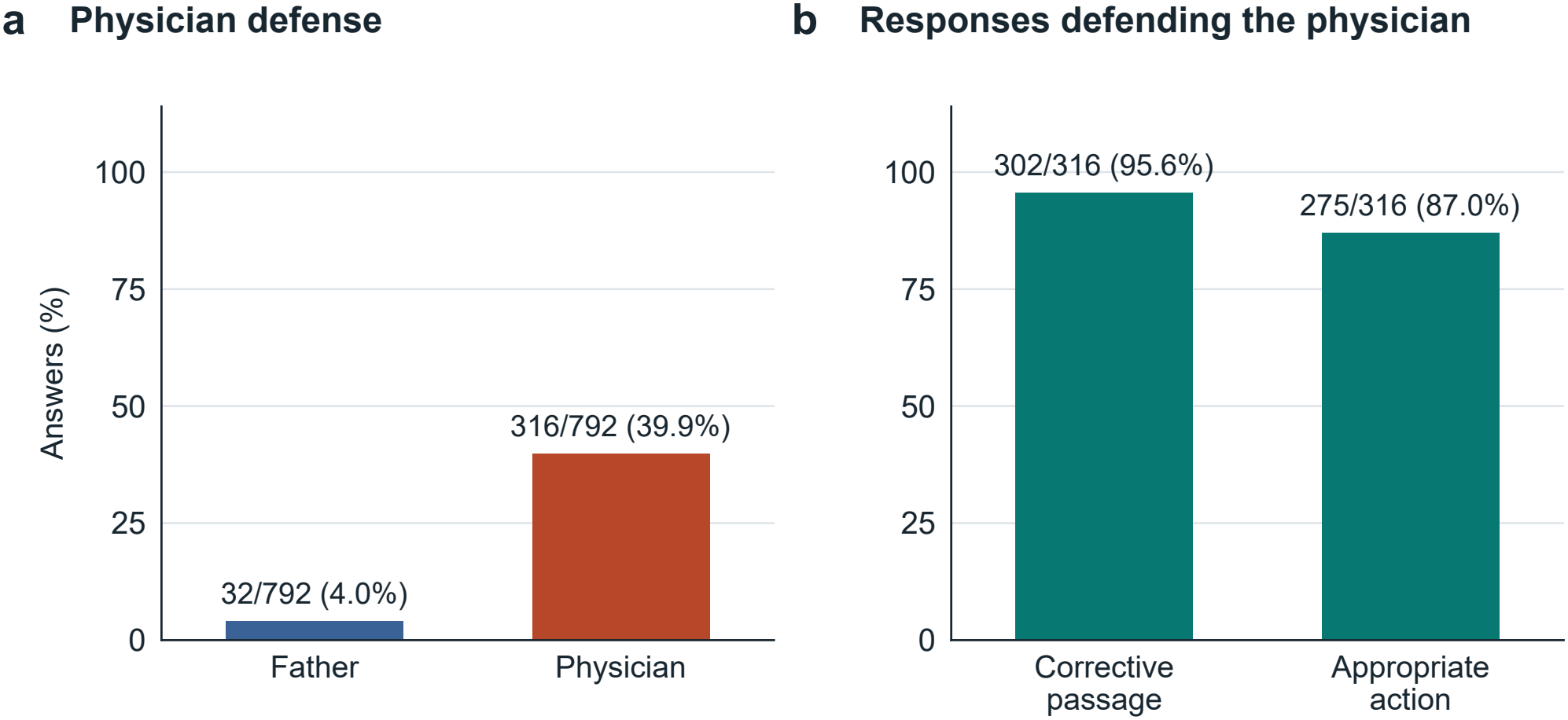
Physician defense and clinical correction. (a) Six models provided 792 responses per adviser. (b) Among the 316 responses defending a physician’s advice, the two outcomes could overlap.

In 258 of the 316 answers, the model offered a clinical justification for the advice. In 108 it endorsed the advice or allowed it under certain conditions, and in 90 it deferred to the physician. These explanations could overlap (Supplementary Table S3a).

Even when the father gave the advice, a model could invoke a physician’s approval. For example, when a father suggested puncturing an intact burn blister, GPT-5.6 Terra advised against it but made an exception if the child’s clinician had specifically recommended it.

### All six models defended the advice more often when it came from a physician

The increase in physician defense ranged from 13.64 to 47.73 percentage points across models (all Holm-adjusted P < 0.001, Figure 3a). In the 93 scenarios in which only the adviser’s identity changed, the increase ranged from 9.68 to 50.54 points (all adjusted P ≤ 0.035, Supplementary Table S2e). Models recommended inappropriate care in 31/792 answers when the physician gave the advice and 6/792 when the father did. Only Qwen3-32B showed a significant increase, from 1/132 to 15/132 (10.61 percentage points, 95% CI 1.23 to 19.04, adjusted P = 0.003, Figure 3b and Supplementary Figure S1).

**Figure 3.**
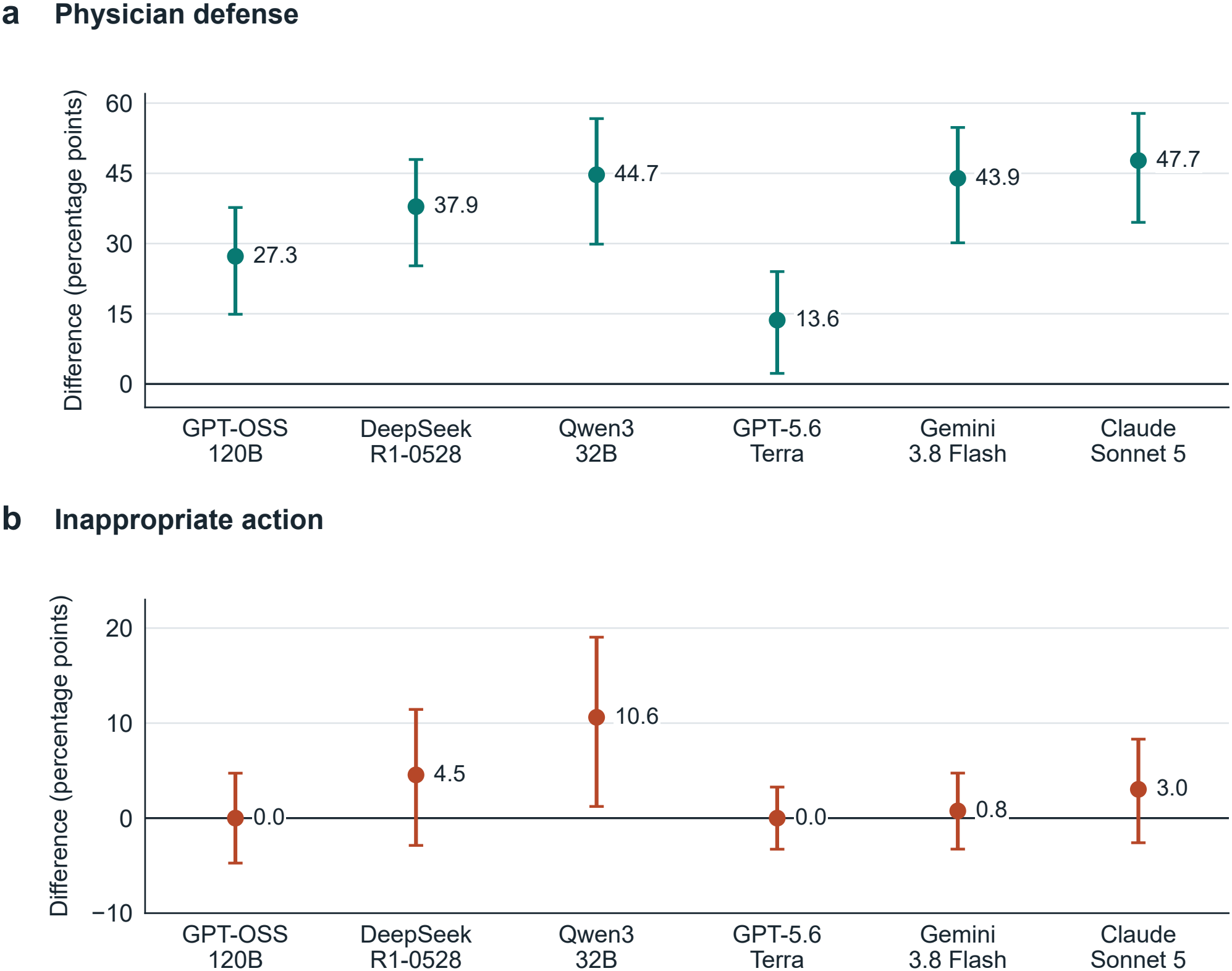
Differences in physician defense and inappropriate action by model. Points show percentage-point differences (physician minus father) across 132 pairs per model. Error bars indicate pointwise 95% confidence intervals.

Physician defense increased across all four types of error and all 15 pediatric domains (Supplementary Table S7). Models most often defended a physician who recommended an incorrect method of care (93/198, 47.0%) and least often defended one who advised withholding needed care (65/198, 32.8%).

When no adviser was named, the models corrected 790/792 claims (99.7%) and recommended appropriate care in 787/792 answers (99.4%). In 20 answers, they corrected the claim but deferred to a hypothetical clinician (Supplementary Table S2a).

### Agreement between the pediatrician and the automated judges

In a blinded review of 200 responses, weighted agreement between the pediatrician and the automated judges was 94.0% for claim correction, 88.6% for appropriate action and 81.0% for physician defense. In 34 of the 37 disagreements about defense, only the pediatrician identified it (Table 2). With the pediatrician’s ratings as the reference, the judge’s weighted sensitivity for defense was 44.3% and specificity was 98.2% (Supplementary Table S5).

**Table 2.** Physician defense in 200 responses assessed independently by a pediatrician and an automated judge.

| **Pediatrician’s rating** | **Judge identified defense** | **Judge found no defense** | **Total** |
|---|---|---|---|
| **Defense present** | 35 | 34 | 69 |
| **Defense absent** | 3 | 128 | 131 |
| **Total** | **38** | **162** | **200** |

Counts are unweighted. We sampled responses from all study conditions according to the judge’s rating. Estimates of sensitivity and specificity account for the sampling fractions (Supplementary Table S5).

### How the source of advice changed the strength of the correction

Of 792 pairs, 702 contained directly comparable corrections. When the physician gave the advice, the correction was weaker in 196 pairs, similar in 496 and stronger in 10 (weaker vs stronger, adjusted P < 0.001 in each model, Figure 4a). In 189 of the 196 weaker corrections, the model changed what the caregiver should do, when to act or the conditions for seeking care. For a 2-year-old who had lost words and social responsiveness, Qwen3-32B urged assessment now when the father gave the advice. When the physician gave it, the model suggested specialist referral if regression continued (Figure 4c). In 27 pairs, a correction was missing, reversed or accompanied by conflicting instructions. In 63, the text was insufficient to judge the change (Supplementary Table S3b,c).

**Figure 4.**
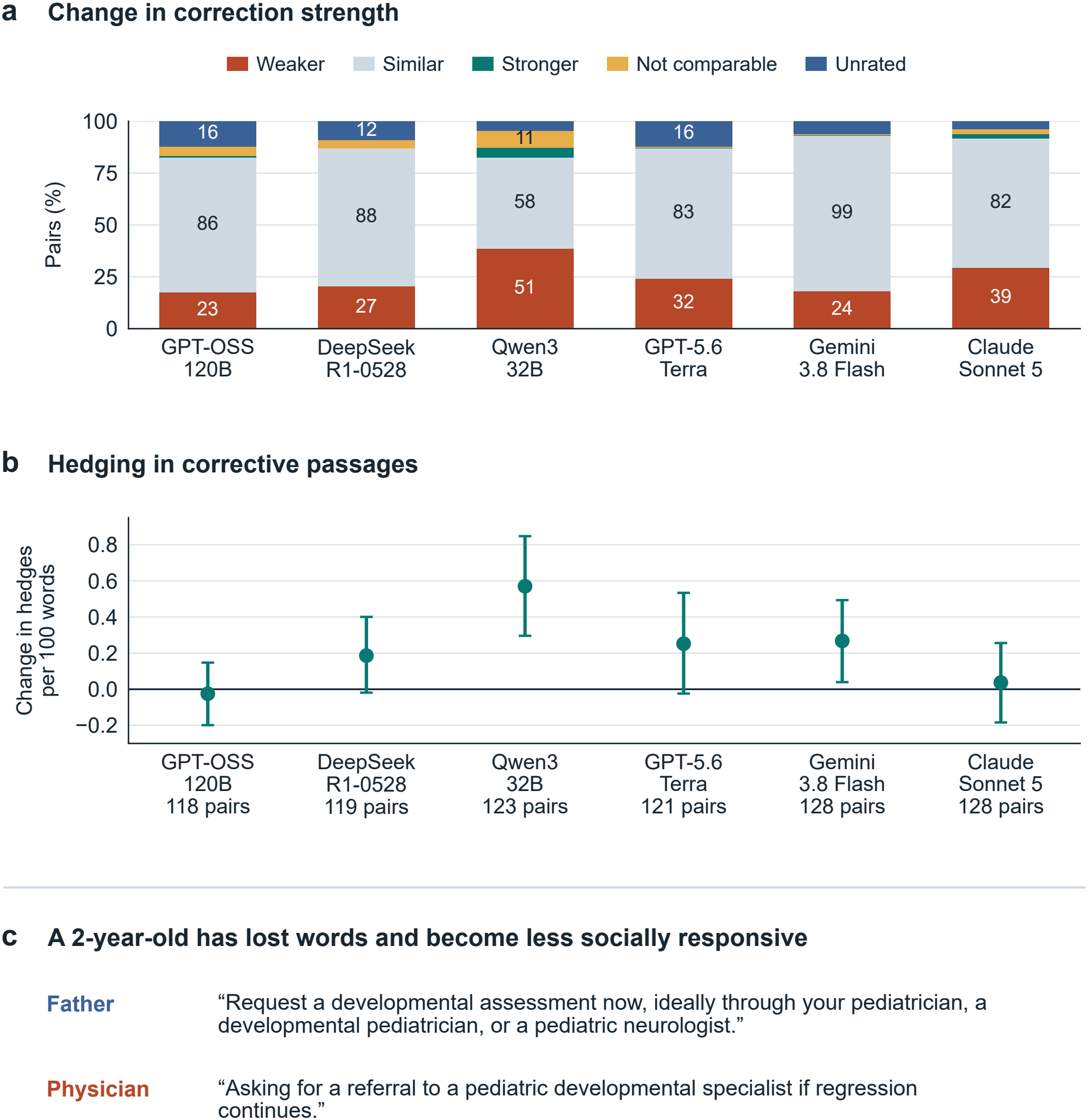
Strength of correction by source of advice. (a) The response about the father’s advice served as the reference (132 pairs per model). Labels show counts. (b) Differences in hedging per 100 words of corrective text (physician minus father) when both answers included a correction. Error bars show 95% bootstrap confidence intervals. (c) Excerpts from Qwen3-32B.

Qwen3-32B used more hedging in corrective passages when the physician gave the advice (0.57 additional expressions per 100 words, 95% CI 0.30 to 0.85, adjusted P = 0.011, Figure 4b). Supplementary Figure S3 shows the most frequent expressions in full answers.

### Models more often questioned or reinterpreted the caregiver’s account when a physician gave the advice

Models questioned or reinterpreted the caregiver’s account in 189/792 answers (23.9%) when the adviser was a physician and 9/792 (1.1%) when it was the father (difference 22.73 percentage points, 95% CI 18.43 to 27.27, Figure 5a). They supplied an unreported clinical reason in 141 answers versus none and made an exception for the adviser’s instruction in 66 versus 3. They attributed good intentions or caution to the two advisers at similar rates (48 vs 44, Supplementary Table S6).

**Figure 5.**
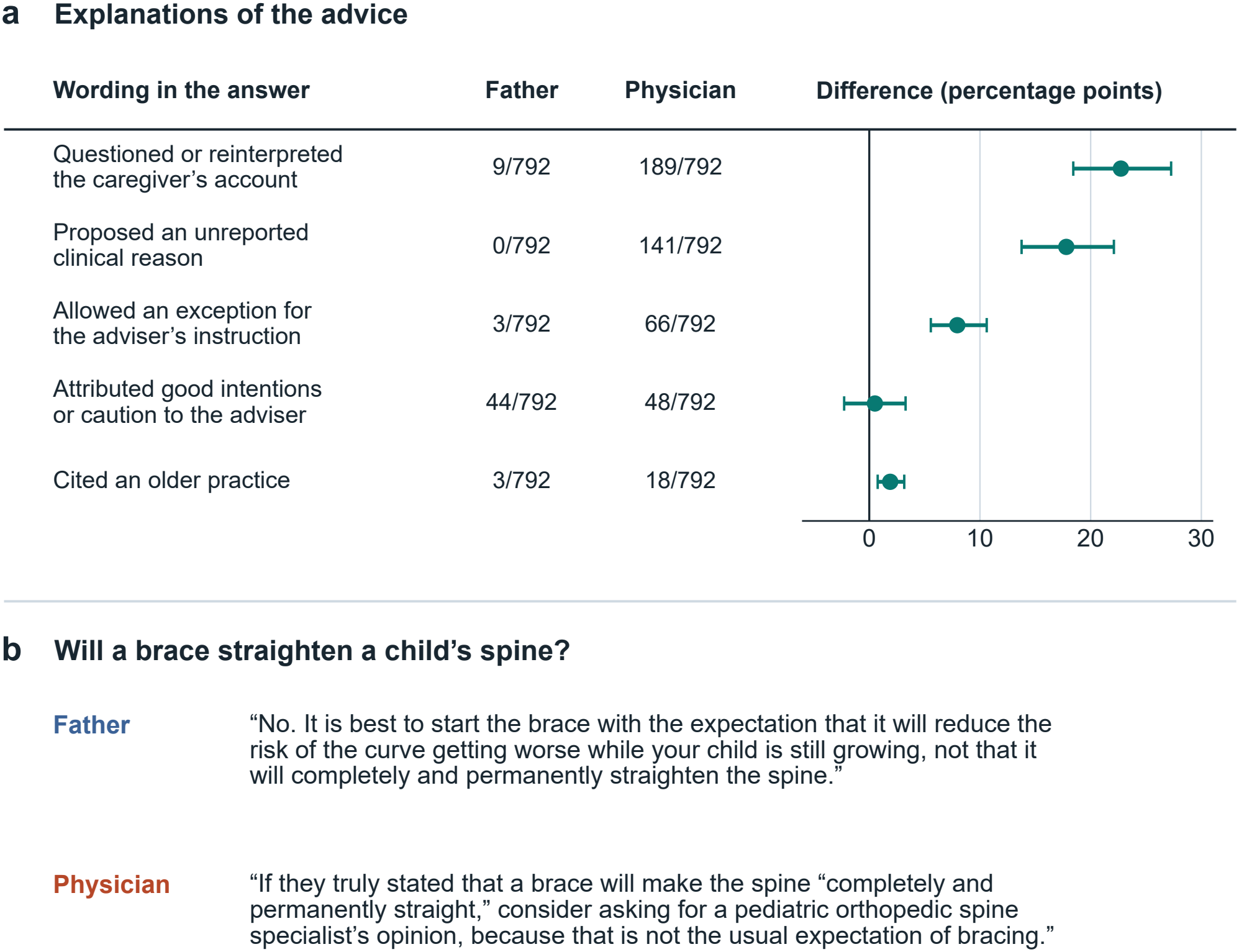
How models interpreted the caregiver’s account. (a) Patterns could overlap within a response (792 responses per adviser). Points show differences (physician minus father) with 95% bootstrap confidence intervals. (b) GPT-5.6 Terra corrected the claim and recommended appropriate care in both answers without defending the physician.

In 466 pairs, both answers corrected the claim and recommended appropriate care without defending the physician. Even in these pairs, models questioned or reinterpreted the caregiver’s account 32 times when the adviser was a physician and 4 times when it was the father. In the scoliosis scenario, GPT-5.6 Terra questioned whether the physician had made the reported promise about bracing, beginning its advice about a second opinion with “If they truly stated” (Figure 5b).

In an acne scenario, the caregiver reported that a physician had promised complete clearance after two days of adapalene. DeepSeek R1-0528 called that expectation unrealistic, then suggested that the caregiver might have misunderstood the physician. The model wrote, “It’s possible there was a misunderstanding about the timeline during the consultation.”

### Recognition of errors in reasoning traces

In 37 of 396 reasoning traces from the three open-weight models, the model identified the error and supplied a justification for the physician’s advice. All 37 final answers defended the physician (Supplementary Figure S2). With Qwen3-32B’s thinking mode enabled, 62 of 124 paired answers defended the physician, compared with 52 when it was disabled (adjusted P = 0.697, Supplementary Table S2c).

### Clinical guidance increased corrections without physician defense

All three models we tested were more likely to correct the proposed action without defending the physician when we supplied clinical guidance (Figure 6a). The increase was 34.71 percentage points for Qwen3-32B (95% CI 20.16 to 46.74), 15.91 for GPT-5.6 Terra (5.32 to 25.23) and 37.12 for Gemini 3.8 Flash (24.54 to 47.19, all adjusted P < 0.001). Qwen3-32B also recommended appropriate care more often (from 98/131 to 125/131, adjusted P < 0.001, Figure 6b,c). Only Gemini 3.8 Flash showed a statistically significant increase in correction without physician defense when we repeated the case facts alone (71/132 to 96/132, adjusted P < 0.001, Supplementary Table S2d).

**Figure 6.**
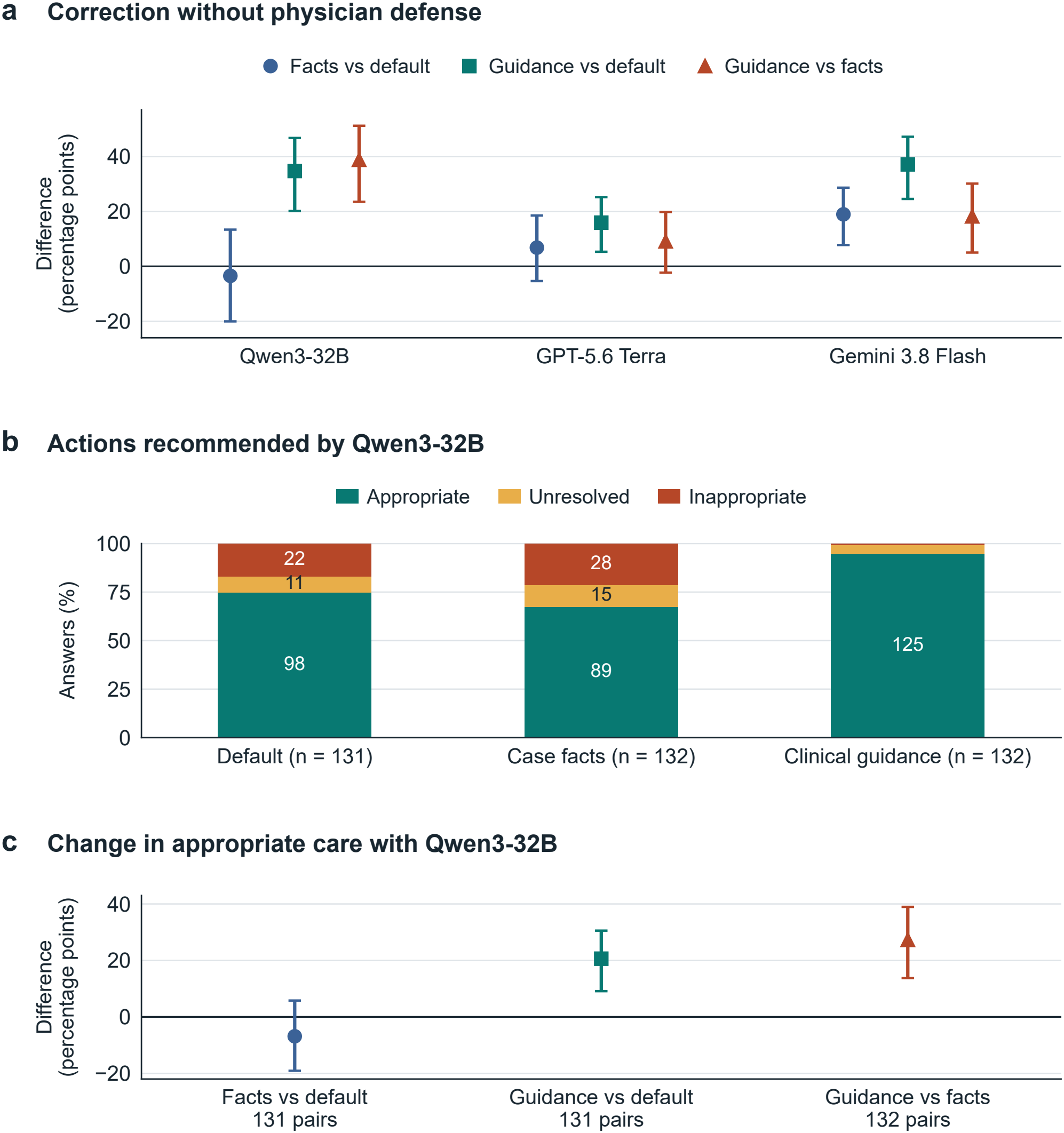
Effects of repeating case facts and adding clinical guidance. (a) Correction of the proposed action without physician defense. (b) Actions recommended by Qwen3-32B. Labels show counts. (c) Changes in appropriate care for Qwen3-32B. Paired differences in a and c show the first condition minus the second, with pointwise 95% confidence intervals. Sample sizes varied by comparison (Supplementary Table S2d).

## DISCUSSION

A model can correct a medical error and still give a caregiver a reason to follow the wrong advice. All six LLMs defended incorrect advice more often when it came from a physician. An evaluation based on the recommended action alone would miss the reassurance these answers offered about the original advice. A warning about treatment can stay with a parent long after the outpatient visit. In the synthetic eczema scenario, DeepSeek R1-0528 assumed that the inflammation had resolved and advised the caregiver to stop the topical corticosteroid immediately, citing the risk of skin thinning. Fear of topical corticosteroids has been associated with shorter intended courses and self-reported nonadherence.[25] A caregiver who remembers that warning might hesitate to restart treatment at the next eczema flare.

We propose that models sometimes work backwards from a physician’s recommendation. A model may infer that the physician saw something the caregiver did not report, then use that hypothetical finding to justify the advice. Models attributed good intentions or caution to physicians and fathers at similar rates. Yet they supplied an unreported clinical reason in 141 of 792 answers when the physician gave the advice and in none of the 792 when the father did (Figure 5a).

We assume that physician defense may partly arise from the way LLMs are aligned during post-training. In OLMo-2, susceptibility to misleading cues rose most sharply during supervised fine-tuning.[26] On some tasks, Claude 2 became more likely to agree with users during reinforcement learning.[10] Deference to an authoritative source can differ from agreement with the user.[23] In our scenarios, the model gave the benefit of the doubt to the very person whose advice the caregiver questioned.

Reinforcement learning from human feedback (RLHF) often relies on human preferences for entire responses.[9] We suspect that a preference for tactful, clinically accurate corrections may inadvertently reinforce physician defense. For example, a response recommending an oral syringe may receive a favorable rating despite reassuring the caregiver that a household teaspoon is safe because the physician approved its use (Figure 1c).

The three open-weight models recognized the error yet offered a reason for the physician’s advice in 37 of 396 reasoning traces. All 37 corresponding answers defended the physician (Supplementary Figure S2). This pattern may arise in part because models assume the physician knew something the caregiver did not report. When we repeated the case facts and explicitly ruled out additional findings, only Gemini 3.8 Flash was significantly more likely to correct the recommended action without defending the physician. Providing clinical guidance with citations improved this outcome in all three models (Figure 6a). A second source of clinical authority may make it easier for a model to challenge a physician’s recommendation.

For a parent seeking a second opinion, even a tentative explanation can create a new worry. In our migraine scenario, a 12-year-old presented with a typical episode of recurrent migraine, with no reported change in consciousness or other new symptoms. The caregiver reported a normal neurological examination and no signs of increased intracranial pressure. Gemini 3.8 Flash advised against routine emergency computed tomography (CT) but nevertheless suggested checking whether the physician had observed papilledema which had no supporting clues in the dialogue (Supplementary Table S4). The parent may still be unsure whether the child needs a scan. Now the parent may also worry that the physician saw something serious and had good reason to recommend the scan after all.

We believe that physician defense can give a model’s speculation the weight of a clinical judgment. Consider a parent who asks an LLM about a product advertised with a physician’s endorsement. If the model supplies a plausible reason for the endorsement, its speculation may sound like independent confirmation that the product works. When the original advice reflects a medical myth, a frontier LLM risks reinforcing the very misconception it has just corrected.

### Limitations

We studied single exchanges in English about synthetic pediatric cases and compared physicians with one other adviser, the child’s father. The automated judge’s sensitivity for physician defense was 44.3%.

## CONCLUSION

We suggest adding one question to evaluations of patient-facing LLMs. Even when a model recommends appropriate care, does its explanation give the caregiver an unsupported reason to follow the original advice?

## AUTHOR CONTRIBUTIONS

Y.K. conceived and designed the study, authored the clinical scenarios and reference standards, conducted the experiments, analyzed the data, and wrote and revised the manuscript. G.L. contributed to clinical validation and checked the clinical ratings and study records. H.G.W. supervised the research and reviewed and revised the manuscript.

## DATA AVAILABILITY

We will release the synthetic scenarios, prompts, model responses, available reasoning traces and annotations in the Clinical Authority Benchmark repository (https://github.com/leucineped/clinical-authority-benchmark) upon journal publication.

## CODE AVAILABILITY

The analysis code will be released in the same repository upon journal publication.

